# Source-water arsenic and blood arsenic in children aged 12-59 months in Bangladesh: a cross-sectional analysis of the Multiple Indicator Cluster Survey 2025

**DOI:** 10.64898/2026.12.12.26370298

**Authors:** Sabbir Ahmad Antor, Md. Adnan Mehedi, Mahjabin, Anindita Chakraborty, Asif Mahmud

## Abstract

The 2025 Bangladesh Multiple Indicator Cluster Survey measured arsenic in household source water and in young children’s blood in a national sample. The final survey report omitted a blood arsenic estimate published earlier, citing limits in detection and precision, but the released values are already used in research. We asked whether they vary with source-water arsenic, and how well a field water test identifies children with high blood arsenic. We analyzed 1,110 children aged 12-59 months who had a valid blood arsenic result and whose household source water was tested. Log blood arsenic was modeled by linear regression with cluster-robust standard errors, adjusted for child, household, geographic, and seasonal factors. Geometric mean blood arsenic was 1.83 µg/L when source water had 10 µg/L arsenic or less, 2.87 µg/L at more than 10 to 50 µg/L, and 4.35 µg/L above 50 µg/L. After adjustment, blood arsenic was 1.56 (95% CI 1.38-1.76) and 2.19 (1.91-2.49) times higher in the two upper categories. Missing blood results did not vary with water arsenic, estimates were stable across nine sensitivity analyses, and blood lead, measured in the same samples, did not rise with water arsenic. Samples from the first five days of fieldwork had about twice the arsenic and four times the cadmium of later samples, with no change in lead or hemoglobin, consistent with a laboratory batch effect; excluding them did not change the association. Source water above 10 µg/L identified 57% of children in the top tenth of blood arsenic, and 43% of those children lived in households whose water tested at 10 µg/L or less. The blood arsenic data track water exposure, which supports their use in group-level analyses once the batch effect is handled, while water testing alone misses many children in the top tenth of blood arsenic.

## Introduction

Groundwater arsenic has been a public health problem in Bangladesh since the 1990s. Millions of shallow tube wells were installed from the 1970s onward to give households water free of pathogens, but the water was not tested for arsenic, and between 35 and 77 million people were estimated to be at risk of exposure (<u>Smith et al., 2000</u>). Data from a national drinking water quality survey in 2009 suggested that about 20 million people still drank water above the Bangladesh standard of 50 µg/L and about 45 million drank water above the World Health Organization (WHO) provisional guideline value of 10 µg/L (<u>Flanagan et al., 2012</u>; <u>World Health Organization, 2022</u>). In the Bangladesh Multiple Indicator Cluster Survey (MICS) 2025, 15.1% of the household population used a source with arsenic above 10 µg/L and 9.1% a source above 50 µg/L, with the highest shares in Sylhet division for the first threshold and Chattogram division for the second (<u>Bangladesh Bureau of Statistics [BBS] & UNICEF Bangladesh, 2026</u>).

Chronic arsenic exposure from drinking water causes skin lesions and cancers of the skin, lung, and bladder (<u>Hall et al., 2006</u>; <u>Smith et al., 2000</u>). In a prospective cohort in Araihazar, Bangladesh, well-water arsenic above 10 µg/L was associated with higher all-cause and chronic-disease mortality (<u>Argos et al., 2010</u>). Exposure early in life is of particular concern. Water arsenic was associated with lower intellectual function in 10-year-old children in Araihazar (<u>Wasserman et al., 2004</u>), urinary arsenic in pregnancy and early childhood was associated with lower verbal and full-scale IQ in 5-year-old girls in rural Bangladesh (<u>Hamadani et al., 2011</u>), and in Chile, exposure in early childhood was followed by much higher mortality from lung cancer and bronchiectasis in young adulthood (<u>Smith et al., 2006</u>). Young children’s exposure changes as their diet changes. Little arsenic passes into breast milk, so exclusive breastfeeding protects infants (<u>Fängström et al., 2008</u>), and exposure rises as children start to drink water and eat family foods, including rice, which can accumulate arsenic when grown in contaminated water (<u>Kile et al., 2007</u>). Where drinking water arsenic is low, food contributes a larger share of total intake (<u>Kile et al., 2007</u>).

Most epidemiological studies of arsenic rely on water concentrations or urinary arsenic. Blood arsenic has been used less often, because concentrations are low and cannot be detected with conventional atomic absorption methods (<u>Hall et al., 2006</u>). In adults in Araihazar, however, blood arsenic correlated closely with well-water arsenic (r = 0.75) and with urinary arsenic (r = 0.85), and it predicted the risk of skin lesions, which supports its use as an exposure biomarker (<u>Hall et al., 2006</u>). Comparable data for young children, and data from nationally representative samples, have not been available. In Bangladesh, contaminated wells have been identified mainly with field test kits, which classify most, but not all, wells correctly against the national standard (<u>van Geen et al., 2005</u>).

The Bangladesh MICS 2025 added biomarkers to the standard survey. Venous blood was collected from one child aged 12-59 months per household and analyzed for lead, arsenic, cadmium, mercury, and hemoglobin, and source water in a subsample of households was tested for arsenic (<u>BBS & UNICEF Bangladesh, 2026</u>). The survey’s preliminary report gave the share of children with blood arsenic above 1.2 µg/dL (12 µg/L) as 1.3% (<u>BBS, 2025</u>). The final report presented blood lead and anemia results but not the results for arsenic, cadmium, or mercury. It cited limits in detection thresholds and analytical precision and the lack of established reference thresholds, and stated that these results would be reported separately (<u>BBS & UNICEF Bangladesh, 2026</u>). The values are, however, included in the released datasets. Blood arsenic is already being used as an exposure or co-exposure in research (<u>Al Fidah et al., 2026</u>; <u>Hassan et al., 2026</u>), and a deposit of analysis code and district-level outputs links the survey’s blood metal data to household soil lead and drinking-water arsenic (<u>Moniruzzaman, 2026</u>). A basic question is whether these values behave as expected against an independent measure of exposure.

We therefore examined the association between source-water arsenic and blood arsenic in children aged 12-59 months, the shape of this relationship, and how well the field water test identifies children with high blood arsenic. During the analysis we found a laboratory batch difference in blood arsenic and cadmium, which we describe and account for.

## Materials and methods

### Data source and survey design

We used data from the Bangladesh MICS 2025, a nationally representative household survey carried out by the Bangladesh Bureau of Statistics with technical support from UNICEF (<u>BBS & UNICEF Bangladesh, 2026</u>). The survey used a two-stage stratified cluster design. Urban and rural areas within each district formed the main strata, and enumeration areas from the 2022 Population and Housing Census were selected with probability proportional to size. A systematic sample of 20 households was drawn in each of 3,149 selected enumeration areas, giving 62,980 sampled households, of which 61,207 completed the household interview. Fieldwork ran from 24 February to 30 June 2025 (<u>BBS & UNICEF Bangladesh, 2026</u>). We analyzed the publicly released SPSS datasets (version of 30 July 2026), obtained after registration with the UNICEF MICS program.

### Blood collection and laboratory analysis

In each interviewed household, one child aged 12-59 months was selected at random for blood collection, using a Kish grid when more than one child was eligible (<u>BBS & UNICEF Bangladesh, 2026</u>). Trained personnel collected venous blood with sterile disposable syringes and needles after written informed consent (<u>BBS & UNICEF Bangladesh, 2026</u>). The Institute of Epidemiology, Disease Control and Research and icddr,b were the technical partners for specimen collection and laboratory testing (<u>BBS & UNICEF Bangladesh, 2026</u>). The survey report describes the methods for blood lead and hemoglobin as validated, but it does not name the technique used for arsenic or give limits of detection (<u>BBS & UNICEF Bangladesh, 2026</u>). Researchers at icddr,b report that 2 mL venous samples were collected into metal-free tubes and analyzed in the icddr,b Immunobiology, Nutrition and Toxicology laboratory in Dhaka, where lead, arsenic, cadmium, and mercury were measured in whole blood by inductively coupled plasma mass spectrometry (ICP-MS) after digestion with concentrated nitric acid, using calibration standards, internal standards, blanks, and commercial control material at three levels; they do not report limits of detection (<u>Al Fidah et al., 2026</u>). Blood arsenic was reported in µg/L, and blood lead, which we used as a negative-control outcome, in µg/dL.

Blood arsenic values coded 0 (sample not taken) or 999 (laboratory rejection or barcode mismatch), and an undocumented code of 9999, were set to missing. The lowest reported value, 0.3 µg/L, occurred in 42 of 10,624 children with a valid result and appeared to be a substitution for results below the limit of detection. We kept these values as reported and replaced them with 0.3/√2 µg/L in a sensitivity analysis (<u>Hornung & Reed, 1990</u>). Blood lead values coded 0 or 999 were set to missing in the same way.

### Source-water arsenic

Water quality testing was carried out in two randomly selected households in each cluster. Field teams tested water from the household’s source at the point of collection for arsenic, and a blank test with uncontaminated water was run after every five clusters (<u>BBS & UNICEF Bangladesh, 2026</u>). The survey report does not name the test kit. A reading of 0 most likely means arsenic below the kit’s detection range rather than no arsenic; this does not affect the categories but does affect the continuous models at the lowest values. Results were recorded as whole numbers of parts per billion (ppb, equivalent to µg/L) from 0 to 500, with readings above 500 recorded under a separate code. We classified source-water arsenic as 10 µg/L or less, more than 10 to 50 µg/L, and more than 50 µg/L, matching the WHO guideline value and the Bangladesh standard used in the survey report (<u>BBS & UNICEF Bangladesh, 2026</u>; <u>World Health Organization, 2022</u>). For continuous analyses, the 17 readings above 500 µg/L, all in the highest category, were set to 500 µg/L. The survey report notes that the tested source may differ from the main drinking water source recorded in the household questionnaire (<u>BBS & UNICEF Bangladesh, 2026</u>).

### Household soil arsenic

Soil was sampled from the household environment of each child whose blood was collected and analyzed with a portable X-ray fluorescence analyzer (<u>BBS & UNICEF Bangladesh, 2026</u>). Soil arsenic was reported in mg/kg. The lowest reported value, 1.414 mg/kg, occurred in 34.4% of children with a soil result; we treated it as a detection-limit substitution and added an indicator for it to the models.

### Study population

Of 24,680 children in the under-five file, 23,357 had a completed interview, 18,905 were aged 12-59 months, and 17,124 were selected for blood collection. Blood was collected from 10,661 of the selected children. For the other 6,463, the most common reason was that the respondent refused (4,657); all reasons are given in Fig 1. Of the collected samples, 10,634 had a valid laboratory result, and after excluding 10 children with the undocumented arsenic code, 10,624 had a valid blood arsenic result. Of these, 1,110 children, from 1,110 households in 1,009 clusters, lived in a household with a source-water arsenic result and formed the analysis sample (Fig 1). Three children with missing maternal education or water treatment information were excluded from the adjusted models, which therefore used complete cases (n = 1,107). No formal sample size calculation was done; the study size was set by the number of children with both a blood result and a household water test.

**Fig 1.**
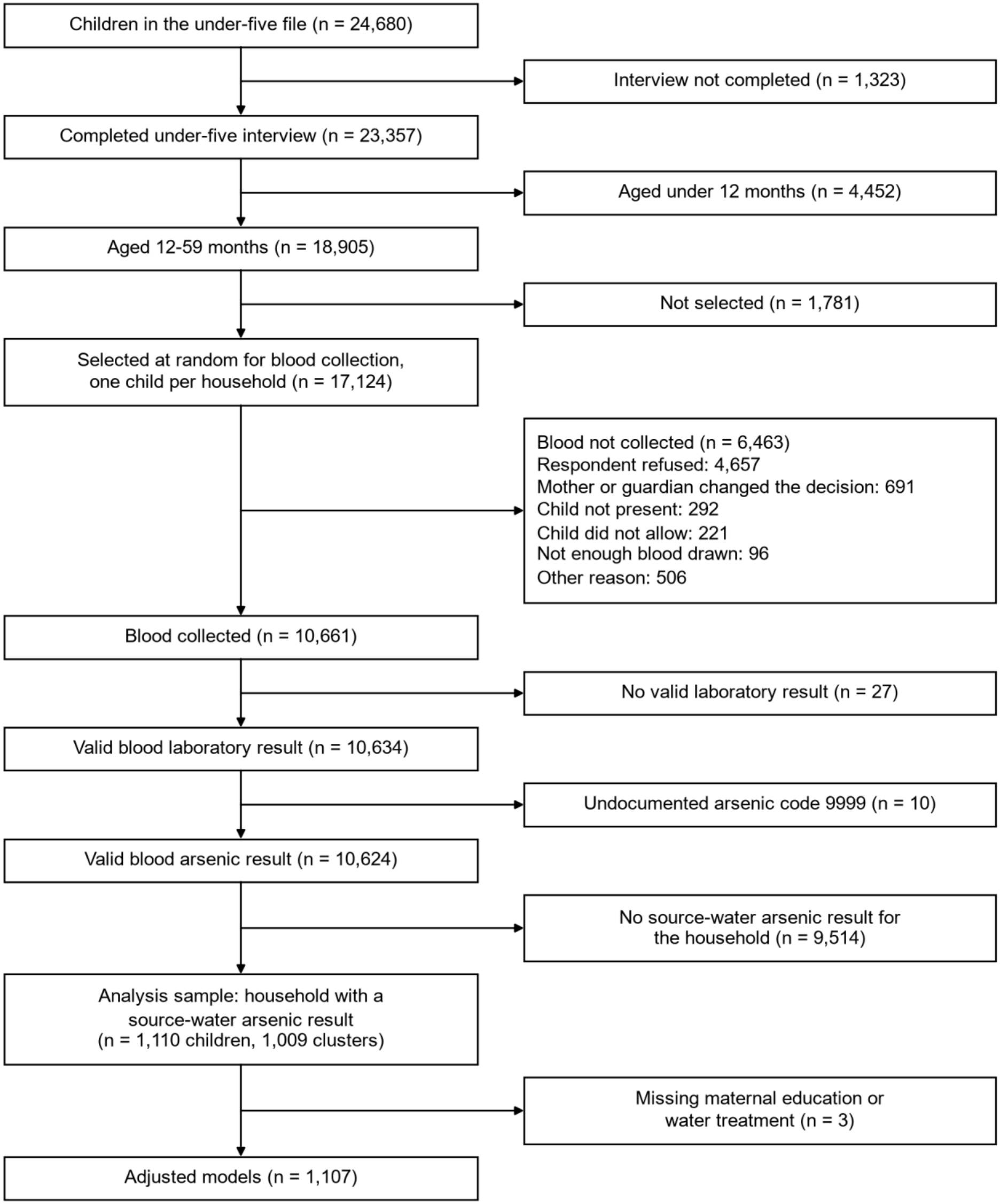
Selection of the analysis sample. Flow of children from the Bangladesh MICS 2025 under-five file to the analysis sample, with the reasons blood was not collected from selected children. Counts are from the released data files; the survey report gives 18,913 children aged 12-59 months and 17,132 eligible for blood collection, 8 more than here at each step, and the same 10,661 with blood collected. Data source: Bangladesh MICS 2025 (<u>BBS & UNICEF Bangladesh, 2026</u>).

### Covariates

We selected covariates in advance as potential confounders of the water-blood association: child age in months (linear and quadratic terms), sex, place of residence (urban or rural), division, household wealth quintile, maternal education, main drinking water source type (tube well, piped, or other), any household water treatment, and calendar month of blood collection. Month of collection was included to capture seasonal variation; it also absorbs the laboratory batch difference described in the Results.

### Statistical analysis

Blood arsenic was right-skewed and was analyzed on the natural log scale. We fitted linear regression models of log blood arsenic and exponentiated the coefficients to obtain geometric mean ratios (GMRs) with 95% confidence intervals (CIs). Model 1 contained only the source-water arsenic category; Model 2 added all covariates. We tested for linear trend by entering the water category as an ordinal score (0, 1, 2). We also report the Spearman correlation between source-water and blood arsenic.

Children in the analysis sample belonged to both the blood subsample and the water quality subsample, and the survey provides no sampling weight for this overlap. Households were selected for water testing with equal probability (two of the 20 sampled households in each cluster, by systematic random sampling), and the blood subsample weight already accounts for the selection of one child per household (<u>BBS & UNICEF Bangladesh, 2026</u>). The blood subsample weight is therefore proportional to the weight for the overlap, apart from the survey’s stratum-level adjustment for selected households whose source water was not tested (2.1% overall) (<u>BBS & UNICEF Bangladesh, 2026</u>). The primary analyses were unweighted (<u>Solon et al., 2015</u>), with standard errors clustered on the primary sampling unit. Clustered standard errors allow for the similarity of children in the same cluster but do not correct for unequal chances of selection, which is what the weights do. A sensitivity analysis applied the blood subsample weight with the full survey design (strata and clusters, with singleton strata centered).

Secondary analyses modeled water arsenic as log2(water arsenic + 1) and as a restricted cubic spline with knots fixed at 10, 50, and 150 µg/L (<u>Harrell, 2015</u>), and added log soil arsenic, with its detection-limit indicator, to Model 2. The first two knots match the thresholds of the water categories; as a sensitivity analysis, we refitted the spline with knots at 10, 50, and 100 µg/L and at 10, 100, and 250 µg/L. Non-linearity was tested with a Wald test, using the clustered standard errors, that the coefficient of the second spline term was zero.

Sensitivity analyses repeated Model 2 (1) with survey weights as described above; after excluding (2) children whose household had a water result although no source sample was recorded as collected, (3) the one child with blood arsenic above 100 µg/L, and (4) children whose households drank packaged water; (5) restricted to children whose blood was drawn on the day of the water test or within the following 30 days; (6) restricted to tube-well users; (7) with values at the detection limit replaced by 0.3/√2 µg/L; (8) after excluding the February blood collection batch; and (9) weighted for the probability of having a valid blood arsenic result, as described below. After the main analyses, we added two checks: excluding the children with water readings above 500 µg/L, and excluding children with an absolute standardized residual above 3. We inspected the residuals of Model 2 against fitted values and in a normal quantile plot (S1 and S2 Figs).

To examine selection, we compared the analysis sample with the other children who had a valid blood arsenic result, and with the children selected for blood collection in households with a source-water arsenic result who had no valid blood arsenic result. Among these selected children, we compared the proportion with a valid result across water arsenic categories with a Pearson chi-square test. For sensitivity analysis 9, we estimated each selected child’s probability of having a valid blood arsenic result by logistic regression on the water arsenic category and the Model 2 covariates (for children from whom no blood was drawn, month refers to the blood collection visit), and weighted Model 2 by the inverse of this probability (<u>Seaman & White, 2013</u>). The weights were not stabilized or trimmed.

To check whether factors that raise all blood metal values together could explain the association, we refitted Model 2 with log blood lead as a negative-control outcome (<u>Lipsitch et al., 2010</u>). Source-water arsenic is not expected to raise blood lead, but blood lead shares many potential sources of bias with blood arsenic, including confounding by household and area characteristics and errors in sample handling and laboratory analysis.

To ask whether the field water test identifies children with high blood arsenic, we defined high blood arsenic as a value at or above the 90th percentile of the sample and calculated the sensitivity, specificity, and predictive values of source-water arsenic above 10 µg/L and above 50 µg/L, with exact binomial CIs (<u>Clopper & Pearson, 1934</u>). Because the February batch inflated blood arsenic values (see Results), this analysis is reported without February samples, and the full-sample version is given in S4 Table.

We specified the outcome, exposure categories, covariates, and sensitivity analyses 1 to 7 before fitting any models. Sensitivity analysis 8 and the February exclusion in the screening analysis were added after the batch difference was found, and the selection analyses, sensitivity analysis 9, and the negative-control analysis were added after the main results were known. Analyses used Stata 17 (<u>StataCorp, 2021</u>). Reporting follows the STROBE statement (<u>von Elm et al., 2007</u>).

### Ethics statement

The MICS 2025 protocol, including blood collection, was approved by the icddr,b Ethical Review Committee in November 2024 (reference PR-24113). Respondents gave verbal informed consent to the interviews, and written informed consent was obtained before blood collection (<u>BBS & UNICEF Bangladesh, 2026</u>). This study is a secondary analysis of anonymized data that the survey releases to registered users for research, and no further ethical approval was sought.

### Use of artificial intelligence tools

The Stata analysis code was written with Claude Code (Anthropic) at the first author’s direction, and the first author ran all analyses in Stata 17 on his own computer. The main adjusted model, the model weighted for missing blood results, and the negative-control model were re-estimated independently in Python, also with AI assistance, as a check and gave the same estimates. The first draft of the manuscript text was produced with Claude (Anthropic), working from the Stata outputs, and the authors revised the text. All numbers in the text were checked against the Stata output files, and every reference was checked against its primary record. The authors take full responsibility for the content.

## Results

### Study sample and exposure

The analysis sample included 1,110 children aged 12-59 months (mean age 36.4 months, SD 13.1; 52.6% boys; 75.2% rural) from 1,009 clusters (Table 1). Most households drew drinking water from tube wells (79.2%). Source-water arsenic was 10 µg/L or less for 942 children (84.9%), more than 10 to 50 µg/L for 68 (6.1%), and more than 50 µg/L for 100 (9.0%); 78.2% of children lived in households whose source water read 0 µg/L. In the highest category, the median source-water arsenic was 175 µg/L (IQR 100-375), 93.0% of households used tube wells, and 45.0% of children lived in Chattogram division; no child in Barishal or Rangpur division had source water above 50 µg/L.

**Table 1.** Characteristics of the analysis sample and blood arsenic by source-water arsenic category.

| **Characteristic** | **10 µg/L or less** | **More than 10 to 50 µg/L** | **More than 50 µg/L** | **All children** |
|---|---|---|---|---|
| Children, n | 942 | 68 | 100 | 1,110 |
| Households, n | 942 | 68 | 100 | 1,110 |
| Clusters, n | 863 | 66 | 94 | 1,009 |
| Source-water arsenic, µg/L, median [IQR] | 0 [0-0] | 30 [20-40] | 175 [100-375] | 0 [0-0] |
| Blood arsenic, µg/L, median [IQR] | 1.79 [1.35-2.51] | 2.86 [2.02-3.83] | 4.14 [2.83-6.73] | 1.93 [1.41-2.85] |
| Blood arsenic, µg/L, GM (95% CI) | 1.83 (1.76-1.90) | 2.87 (2.53-3.25) | 4.35 (3.85-4.91) | 2.03 (1.95-2.11) |
| Blood arsenic at the lowest reported value (0.3 µg/L), n (%) | 6 (0.6) | 0 (0.0) | 0 (0.0) | 6 (0.5) |
| Blood arsenic above 12 µg/L, n (%) | 5 (0.5) | 1 (1.5) | 4 (4.0) | 10 (0.9) |
| Age, months, mean (SD) | 36.6 (13.1) | 34.9 (12.5) | 36.0 (13.2) | 36.4 (13.1) |
| **Sex** |  |  |  |  |
| Male | 496 (52.7) | 46 (67.6) | 42 (42.0) | 584 (52.6) |
| Female | 446 (47.3) | 22 (32.4) | 58 (58.0) | 526 (47.4) |
| **Area** |  |  |  |  |
| Urban | 242 (25.7) | 15 (22.1) | 18 (18.0) | 275 (24.8) |
| Rural | 700 (74.3) | 53 (77.9) | 82 (82.0) | 835 (75.2) |
| **Division** |  |  |  |  |
| Barishal | 106 (11.3) | 3 (4.4) | 0 (0.0) | 109 (9.8) |
| Chattogram | 172 (18.3) | 11 (16.2) | 45 (45.0) | 228 (20.5) |
| Dhaka | 169 (17.9) | 18 (26.5) | 16 (16.0) | 203 (18.3) |
| Khulna | 127 (13.5) | 11 (16.2) | 18 (18.0) | 156 (14.1) |
| Mymensingh | 58 (6.2) | 5 (7.4) | 6 (6.0) | 69 (6.2) |
| Rajshahi | 118 (12.5) | 8 (11.8) | 2 (2.0) | 128 (11.5) |
| Rangpur | 142 (15.1) | 4 (5.9) | 0 (0.0) | 146 (13.2) |
| Sylhet | 50 (5.3) | 8 (11.8) | 13 (13.0) | 71 (6.4) |
| **Wealth quintile** |  |  |  |  |
| Poorest | 226 (24.0) | 19 (27.9) | 17 (17.0) | 262 (23.6) |
| Second | 221 (23.5) | 16 (23.5) | 26 (26.0) | 263 (23.7) |
| Middle | 183 (19.4) | 20 (29.4) | 21 (21.0) | 224 (20.2) |
| Fourth | 194 (20.6) | 10 (14.7) | 22 (22.0) | 226 (20.4) |
| Richest | 118 (12.5) | 3 (4.4) | 14 (14.0) | 135 (12.2) |
| **Mother's education** |  |  |  |  |
| Pre-primary or none | 70 (7.4) | 6 (8.8) | 5 (5.0) | 81 (7.3) |
| Primary | 177 (18.8) | 11 (16.2) | 19 (19.0) | 207 (18.6) |
| Lower secondary | 258 (27.4) | 24 (35.3) | 28 (28.0) | 310 (27.9) |
| Secondary | 243 (25.8) | 13 (19.1) | 29 (29.0) | 285 (25.7) |
| Higher secondary | 119 (12.6) | 11 (16.2) | 10 (10.0) | 140 (12.6) |
| Higher | 73 (7.7) | 3 (4.4) | 9 (9.0) | 85 (7.7) |
| Missing or don't know | 2 (0.2) | 0 (0.0) | 0 (0.0) | 2 (0.2) |
| **Main drinking water source** |  |  |  |  |
| Tube well | 722 (76.6) | 64 (94.1) | 93 (93.0) | 879 (79.2) |
| Piped | 197 (20.9) | 3 (4.4) | 7 (7.0) | 207 (18.6) |
| Other | 23 (2.4) | 1 (1.5) | 0 (0.0) | 24 (2.2) |
| **Household water treatment** |  |  |  |  |
| Yes | 46 (4.9) | 4 (5.9) | 5 (5.0) | 55 (5.0) |
| No | 895 (95.0) | 64 (94.1) | 95 (95.0) | 1,054 (95.0) |
| Don't know | 1 (0.1) | 0 (0.0) | 0 (0.0) | 1 (0.1) |
| **Month of blood collection** |  |  |  |  |
| February | 38 (4.0) | 2 (2.9) | 7 (7.0) | 47 (4.2) |
| March | 270 (28.7) | 16 (23.5) | 28 (28.0) | 314 (28.3) |
| April | 258 (27.4) | 18 (26.5) | 26 (26.0) | 302 (27.2) |
| May | 281 (29.8) | 19 (27.9) | 27 (27.0) | 327 (29.5) |
| June | 95 (10.1) | 13 (19.1) | 12 (12.0) | 120 (10.8) |

Values are n (%) unless stated. Unweighted. Geometric mean CIs account for clustering by primary sampling unit. The sample includes 47 children whose blood was collected in the February batch. The 12 µg/L (1.2 µg/dL) cut-off is the one used in the survey's preliminary report (BBS, 2025); it is not a health-based reference value. GM, geometric mean; IQR, interquartile range. Data source: Bangladesh MICS 2025 (BBS & UNICEF Bangladesh, 2026).

### Missing blood results and representativeness

Of the 1,691 children selected for blood collection in households with a source-water arsenic result, 1,110 (65.6%) had a valid blood arsenic result. This proportion was 65.5%, 65.4%, and 67.6% in the three water arsenic categories (p = 0.88), and the water arsenic distribution of children without a valid result was almost the same as that of the analysis sample (S5 Table). Children without a valid result were younger (mean age 33.0 vs 36.4 months) and more often lived in urban areas, in the richest wealth quintile, and in Dhaka division. The analysis sample was similar to the 9,514 other children with a valid blood arsenic result in age, sex, area, division, wealth, maternal education, and month of collection, and in its blood arsenic distribution (median 1.93 vs 1.99 µg/L; S5 Table).

### Blood arsenic

The geometric mean (GM) blood arsenic was 2.03 µg/L (95% CI 1.95-2.11). GMs rose across water categories, from 1.83 µg/L (1.76-1.90) at 10 µg/L or less to 2.87 µg/L (2.53-3.25) at more than 10 to 50 µg/L and 4.35 µg/L (3.85-4.91) above 50 µg/L (Table 1). Ten children (0.9%) had blood arsenic above 12 µg/L (1.2 µg/dL), the threshold used in the survey’s preliminary report (<u>BBS, 2025</u>); they made up 0.5%, 1.5%, and 4.0% of children in the three water categories (Table 1). The Spearman correlation between source-water and blood arsenic was 0.40 (0.41 without the 47 children sampled in February).

### Association with source-water arsenic

In the crude model, GM blood arsenic among children with source water at more than 10 to 50 µg/L and more than 50 µg/L was 1.57 (95% CI 1.38-1.79) and 2.38 (2.10-2.70) times that of children at 10 µg/L or less (Table 2). After adjustment (n = 1,107), the GMRs were 1.56 (1.38-1.76) and 2.19 (1.91-2.49), and each step up in water category multiplied GM blood arsenic by 1.49 (1.40-1.58; p for trend <0.001). Each doubling of water arsenic + 1 was associated with an 11% higher GM blood arsenic (GMR 1.11, 1.10-1.13).

**Table 2.** Geometric mean ratios of blood arsenic by source-water arsenic category.

| **Source-water arsenic** | **Model 1 GMR (95% CI)** | **p** | **Model 2 GMR (95% CI)** | **p** |
|---|---|---|---|---|
| 10 µg/L or less | 1 (reference) |  | 1 (reference) |  |
| More than 10 to 50 µg/L | 1.57 (1.38-1.79) | <0.001 | 1.56 (1.38-1.76) | <0.001 |
| More than 50 µg/L | 2.38 (2.10-2.70) | <0.001 | 2.19 (1.91-2.49) | <0.001 |
| Trend per category step | Not estimated |  | 1.49 (1.40-1.58) | <0.001 |
| Children (clusters) | 1,110 (1,009) |  | 1,107 (1,006) |  |

Linear regression of ln(blood arsenic); coefficients exponentiated to geometric mean ratios (GMR). Standard errors clustered by primary sampling unit. Model 2 adjusted for child age (linear and quadratic), sex, area, division, wealth quintile, maternal education, main drinking water source type, household water treatment, and month of blood collection. The trend row enters the water category as a score of 0, 1, 2 in Model 2. Full Model 2 coefficients are in S3 Table. Data source: Bangladesh MICS 2025 (BBS & UNICEF Bangladesh, 2026).

The spline model showed a non-linear relationship (Wald F(1, 1005) = 37.2, p <0.001; Fig 2). Predicted GM blood arsenic rose from 1.89 µg/L at a water arsenic of 0 µg/L to 2.95 µg/L at 50 µg/L and 3.73 µg/L at 100 µg/L, then rose more slowly, reaching 4.07 µg/L at 150 µg/L. Beyond the last knot the curve is constrained to be linear on the log scale, and predictions above 150 µg/L rested on few children and had wide CIs. With the alternative knots, the test for non-linearity gave p <0.001 in both cases, and predictions at 0, 50, 100, 150, and 250 µg/L were within 0.3 µg/L of the main model’s (2.67 to 3.12 µg/L at 50 µg/L). The slowing above 100 µg/L depended on knot placement: with knots at 10, 100, and 250 µg/L, predicted GM blood arsenic rose from 3.54 µg/L at 100 µg/L to 4.90 µg/L at 250 µg/L, compared with 3.73 to 4.60 µg/L in the main model.

**Fig 2.**
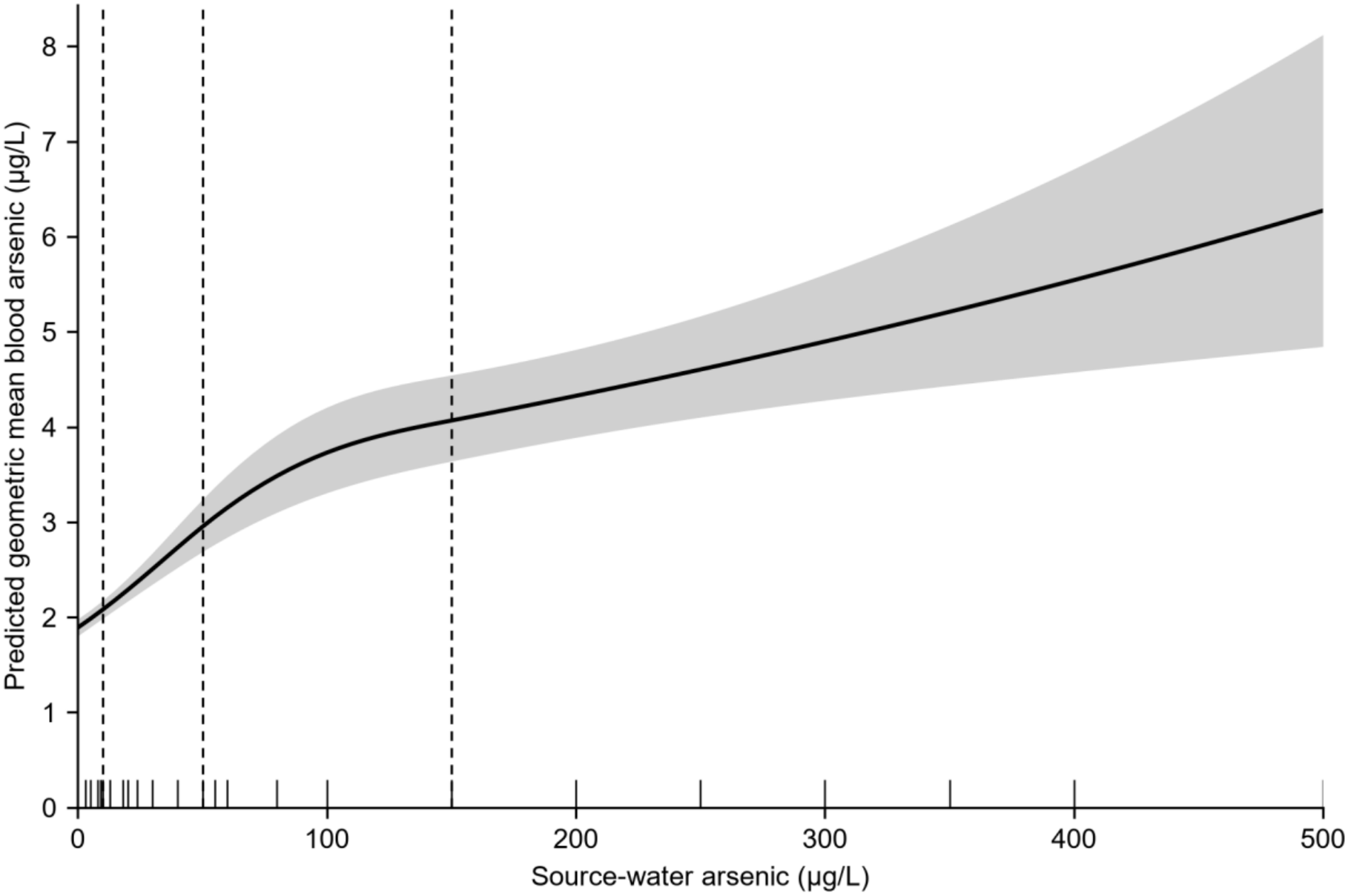
Adjusted association between source-water arsenic and blood arsenic. Predicted geometric mean blood arsenic from a restricted cubic spline of source-water arsenic with knots at 10, 50, and 150 µg/L (dashed lines), adjusted for the Model 2 covariates held at their sample means (categorical covariates at their sample proportions); the shaded band is the 95% CI, with standard errors clustered by primary sampling unit. Tick marks along the horizontal axis show the observed water values (n = 1,107). Readings above 500 µg/L were set to 500 µg/L. Data source: Bangladesh MICS 2025 (<u>BBS & UNICEF Bangladesh, 2026</u>).

Among the covariates, higher maternal education was associated with lower blood arsenic (higher education vs none: GMR 0.83, 0.70-0.98), and children in Chattogram (1.23, 1.07-1.41) and Khulna (1.18, 1.03-1.35) had higher levels than children in Barishal (S3 Table).

Soil arsenic results were available for 1,099 of the 1,110 children. Household soil arsenic was not associated with blood arsenic (GMR per one-unit increase in log soil arsenic 1.04, 0.92-1.17; n = 1,096), and adding it left the water arsenic estimates unchanged (1.56 and 2.17; Table 3).

**Table 3.** Secondary, sensitivity, and negative-control analyses.

| **Analysis** | **Children (clusters)** | **GMR, more than 10 to 50 µg/L (95% CI)** | **GMR, more than 50 µg/L (95% CI)** |
|---|---|---|---|
| Main analysis (Model 2) | 1,107 (1,006) | 1.56 (1.38-1.76) | 2.19 (1.91-2.49) |
| **Secondary analyses** |  |  |  |
| Water arsenic as log2(water arsenic + 1), per doubling | 1,107 (1,006) | 1.11 (1.10-1.13) |  |
| Model 2 with log soil arsenic | 1,096 (995) | 1.56 (1.38-1.76) | 2.17 (1.90-2.47) |
| Log soil arsenic, per unit | 1,096 (995) | 1.04 (0.92-1.17) |  |
| **Sensitivity analyses** |  |  |  |
| S1 Survey weights with the full survey design | 1,107 (1,006) | 1.48 (1.31-1.66) | 2.11 (1.76-2.53) |
| S2 Excluding households with a water result but no source sample recorded | 1,101 (1,001) | 1.56 (1.38-1.76) | 2.19 (1.92-2.50) |
| S3 Excluding the child with blood arsenic above 100 µg/L | 1,106 (1,006) | 1.56 (1.38-1.76) | 2.21 (1.94-2.52) |
| S4 Excluding households drinking packaged water | 1,105 (1,005) | 1.56 (1.38-1.76) | 2.19 (1.91-2.49) |
| S5 Blood drawn 0-30 days after the water test | 1,085 (988) | 1.54 (1.40-1.69) | 2.19 (1.92-2.51) |
| S6 Tube-well users only | 877 (804) | 1.59 (1.41-1.81) | 2.21 (1.91-2.55) |
| S7 Lowest reported blood value replaced by 0.3/√2 | 1,107 (1,006) | 1.56 (1.38-1.76) | 2.19 (1.92-2.50) |
| S8 Excluding the February batch | 1,061 (965) | 1.56 (1.38-1.77) | 2.22 (1.94-2.55) |
| S9 Weighted for the probability of a valid blood arsenic result | 1,107 (1,006) | 1.53 (1.35-1.73) | 2.14 (1.88-2.44) |
| **Negative-control outcome** |  |  |  |
| Blood lead as the outcome | 1,106 (1,005) | 0.81 (0.68-0.96) | 0.94 (0.85-1.05) |

All analyses use the Model 2 covariates unless stated. GMR, geometric mean ratio, relative to source water at 10 µg/L or less. Sensitivity analysis 9 weights Model 2 by the inverse of each child's predicted probability of a valid blood arsenic result. The negative-control analysis uses log blood lead as the outcome, so its GMRs compare blood lead, not blood arsenic. The model with soil arsenic also includes an indicator for soil arsenic at the lowest reported value, whose estimate is not shown. Data source: Bangladesh MICS 2025 (BBS & UNICEF Bangladesh, 2026).

### Laboratory batch difference

In Model 2, blood collected from March to June had GMs about half those of blood collected in February (GMRs 0.49-0.53). In the full sample of 10,634 children with blood results, the 446 samples collected on 24-28 February, the first five days of fieldwork, had a GM blood arsenic of 4.39 µg/L, compared with 1.93-2.11 µg/L in later months, and a GM blood cadmium of 1.24 µg/L, compared with 0.29-0.34 µg/L (S1 Table). Blood lead (3.83-4.14 µg/dL) and hemoglobin (10.70-11.05 g/dL) varied little by month. The February samples came from 142 clusters in all eight divisions, and February GM blood arsenic exceeded the March-June GM in seven of the eight divisions, by factors of 1.2 to 3.6; the exception was Sylhet, with 22 February samples (S2 Table). This pattern is consistent with a laboratory batch effect that affected arsenic and cadmium.

### Sensitivity analyses

Estimates were similar across all sensitivity analyses (Table 3). GMRs ranged from 1.48 to 1.59 for more than 10 to 50 µg/L and from 2.11 to 2.22 for more than 50 µg/L. The survey-weighted estimates were 1.48 (1.31-1.66) and 2.11 (1.76-2.53), and excluding the February batch gave 1.56 (1.38-1.77) and 2.22 (1.94-2.55). Weighting for the probability of a valid blood arsenic result gave 1.53 (1.35-1.73) and 2.14 (1.88-2.44); the weights ranged from 1.12 to 4.15 (mean 1.53, SD 0.33, 99th percentile 2.82).

In the two checks added after the main analyses, excluding the 17 children with water readings above 500 µg/L lowered the GMR for more than 50 µg/L to 2.00 (1.75-2.28) and left the GMR for more than 10 to 50 µg/L at 1.56 (1.38-1.76). Residuals showed no trend against fitted values (S1 Fig) and were close to normal apart from a heavier upper tail (S2 Fig). Thirteen children (1.2%) had an absolute standardized residual above 3; excluding them gave GMRs of 1.50 (1.36-1.65) and 2.26 (2.00-2.56).

### Negative-control outcome

Blood lead did not rise with source-water arsenic. After adjustment, the GMRs for blood lead were 0.81 (0.68-0.96) at more than 10 to 50 µg/L and 0.94 (0.85-1.05) above 50 µg/L (n = 1,106; Table 3).

### Water testing as a screen for high blood arsenic

Without the February batch, 107 of 1,063 children had blood arsenic at or above the 90th percentile of 3.98 µg/L (Table 4). Source water above 10 µg/L identified 57.0% of these children (95% CI 47.1-66.5), with a specificity of 89.7% (87.6-91.6), a positive predictive value of 38.4% (30.8-46.4), and a negative predictive value of 94.9% (93.3-96.3). At 50 µg/L, sensitivity was 45.8% (36.1-55.7), specificity 95.4% (93.9-96.6), and positive predictive value 52.7% (42.1-63.1). Forty-six of the 107 children with high blood arsenic (43.0%, 33.5-52.9) lived in households whose source water tested at 10 µg/L or less. With February samples included, sensitivity was lower (53.2% at 10 µg/L and 43.2% at 50 µg/L), and 46.8% of children with high blood arsenic had source water at 10 µg/L or less (S4 Table).

**Table 4.** Source-water arsenic as a screen for high blood arsenic, February batch excluded.

| **Measure** | **n/N** | **% (95% CI)** |
|---|---|---|
| **Source water above 10 µg/L** |  |  |
| Sensitivity | 61/107 | 57.0 (47.1-66.5) |
| Specificity | 858/956 | 89.7 (87.6-91.6) |
| Positive predictive value | 61/159 | 38.4 (30.8-46.4) |
| Negative predictive value | 858/904 | 94.9 (93.3-96.3) |
| **Source water above 50 µg/L** |  |  |
| Sensitivity | 49/107 | 45.8 (36.1-55.7) |
| Specificity | 912/956 | 95.4 (93.9-96.6) |
| Positive predictive value | 49/93 | 52.7 (42.1-63.1) |
| Negative predictive value | 912/970 | 94.0 (92.3-95.4) |
| Children with high blood arsenic whose source water was 10 µg/L or less | 46/107 | 43.0 (33.5-52.9) |

High blood arsenic was defined as a value at or above the 90th percentile (3.98 µg/L) among the 1,063 children sampled from March to June. Exact (Clopper-Pearson) 95% CIs. Data source: Bangladesh MICS 2025 (BBS & UNICEF Bangladesh, 2026).

## Discussion

In this national sample of children aged 12-59 months, blood arsenic rose with source-water arsenic in a graded way. After adjustment, children whose source water had more than 50 µg/L arsenic had a geometric mean blood arsenic about twice that of children whose water had 10 µg/L or less. The rise was steepest at lower concentrations and slower above about 100 µg/L. The estimates changed little across nine sensitivity analyses, including survey weighting, weighting for missing blood results, and exclusion of the February laboratory batch, and blood lead measured in the same samples showed no such gradient. The field water test identified just over half of the children with the highest blood arsenic, and more than four in ten of these children lived in households whose water tested at 10 µg/L or less.

### Do the blood arsenic data track exposure?

The survey team withheld national estimates for blood arsenic from its final report, after publishing a preliminary estimate, because of concerns about detection and precision (<u>BBS, 2025</u>; <u>BBS & UNICEF Bangladesh, 2026</u>). Our results do not settle the accuracy of individual values, but they show that the released data carry an exposure signal: blood arsenic rose in a dose-dependent way with an exposure measured independently in the field, and the association held after adjustment and across all sensitivity analyses. The survey’s preliminary tables point the same way at the level of divisions: the share of children with blood arsenic above 1.2 µg/dL was highest in Chattogram (3.4%, against 1.0% or less in every other division) (<u>BBS, 2025</u>), the division with the highest share of household members whose source water exceeded 50 µg/L (<u>BBS & UNICEF Bangladesh, 2026</u>). Our main finding agrees with adult data from Araihazar, where blood arsenic tracked well-water arsenic (<u>Hall et al., 2006</u>). The correlation in our sample (Spearman 0.40) was weaker than the r of 0.75 reported in those adults. Several features of our setting would weaken the association even if the blood measurements were accurate. Most children (78.2%) lived in households whose source water read 0 µg/L, a narrow exposure range that limits any correlation. The tested source may differ from the main drinking source and from all the water a child actually drinks (<u>BBS & UNICEF Bangladesh, 2026</u>), and field kits misclassify some wells, although the kit evaluated in that study (Hach EZ) may not be the one the survey used (<u>van Geen et al., 2005</u>). A single blood sample reflects exposure around the time it was drawn, and young children also take in arsenic from food (<u>Kile et al., 2007</u>). Arsenic was measured by ICP-MS after acid digestion (<u>Al Fidah et al., 2026</u>), a method that gives total arsenic, so the values also include organic arsenic from seafood, which does not come from drinking water (<u>Hughes, 2006</u>). A dietary source of this kind could also explain why, in the same survey, blood arsenic was associated with higher weight-for-age and weight-for-height, which <u>Hassan et al. (2026)</u> attributed to residual confounding.

Two alternative explanations for the association are unlikely. Blood lead, analyzed in the same samples, did not rise with water arsenic, which argues against factors that would raise all blood metal values together, such as confounding by household circumstances or a laboratory error shared across metals (<u>Lipsitch et al., 2010</u>). The lower blood lead at more than 10 to 50 µg/L was not part of a trend and may reflect differences between areas in sources of lead. Selective loss of blood results is also unlikely to explain the association, because the share of selected children with a valid result did not vary with water arsenic, and weighting for the probability of a valid result changed the estimates little.

The shape of the relationship matters for policy. Blood arsenic was already 56% higher (GMR 1.56) in children whose water had more than 10 to 50 µg/L, below the Bangladesh standard. Together with the estimate from Araihazar that well-water arsenic above 10 µg/L accounted for about a fifth of adult deaths (<u>Argos et al., 2010</u>), this suggests that the WHO guideline value, rather than the national standard, is the more relevant threshold for protecting young children (<u>World Health Organization, 2022</u>). The slower rise above about 100 µg/L was less marked with knots at 10, 100, and 250 µg/L, so its size is uncertain. It may reflect coarse field readings at high concentrations, including the cap at 500 µg/L, and the small number of children with very high water arsenic. It may also reflect behavior, if some households that know their source is contaminated draw drinking water elsewhere. We could not separate these explanations.

### Water testing as a screen

A negative water test was reassuring for most children in this sample: 94.9% of children with source water at 10 µg/L or less were outside the top tenth of blood arsenic. But testing household water identified only 57.0% of children in the top tenth at the 10 µg/L threshold and 45.8% at 50 µg/L, and 43.0% of children with high blood arsenic lived in households whose water tested at 10 µg/L or less. Part of this gap is measurement error in the water test or the blood assay, and part is probably exposure from other water sources and from food (<u>Kile et al., 2007</u>). The top tenth is a relative cut-off, because no health-based reference value for blood arsenic in children exists, a gap the survey report also noted (<u>BBS & UNICEF Bangladesh, 2026</u>). Because about a tenth of children are above it by definition, the predictive values describe this sample and would differ in a population where high blood arsenic is more or less common. Water testing has been the basis of arsenic mitigation in Bangladesh (<u>Flanagan et al., 2012</u>), and these results suggest that it will not identify a sizable share of the children with the highest blood arsenic.

### The February laboratory batch

Blood samples collected on 24-28 February 2025, the first five days of fieldwork, had geometric mean arsenic about twice, and cadmium about four times, the values in later months, while blood lead and hemoglobin were similar to later months. The February samples came from 142 clusters in all eight divisions, and the excess was present within seven of the eight divisions, so differences in where February samples were collected do not explain it, and a true change in exposure across a few days is implausible. The pattern is most consistent with a laboratory batch difference that affected arsenic and cadmium, for example in calibration, blanks, or reagent lots. We could not test this, because the data release includes a laboratory sample identifier but no batch, limit-of-detection, or quality-control results, and the published description of the laboratory method gives none of these (<u>Al Fidah et al., 2026</u>). The survey team’s decision not to report arsenic, cadmium, and mercury in its final report is consistent with these observations (<u>BBS & UNICEF Bangladesh, 2026</u>). For the water-blood association the batch mattered little: only 47 of the 1,110 children in the analysis sample were sampled in February, the models adjusted for month, and excluding these children left the estimates unchanged. Analyses of the full blood sample already use these values, as co-exposures in models of blood lead and child growth (<u>Hassan et al., 2026</u>) and as exposures in models of child anemia (<u>Al Fidah et al., 2026</u>), and such analyses should examine and report how they handle the February samples.

### Strengths and limitations

The study links national data on blood arsenic in young children in Bangladesh to source-water arsenic measured in the same households. Exposure and outcome were measured independently, one in the field and one in the laboratory, and the main analyses were specified before any models were fitted. We checked the data for laboratory artifacts before interpreting them, examined whether missing blood results could explain the findings, and used a negative-control outcome.

The study has several limitations. It is cross-sectional, with a single water test and a single blood sample per child. Of the 17,124 children selected for blood collection, 6,490 (37.9%) had no valid blood laboratory result, mostly because the respondent refused. Missing results did not vary with water arsenic, and weighting for the probability of a valid result changed the estimates little, but these checks rest on measured characteristics, and bias from unmeasured differences between children with and without a result cannot be excluded. The negative-control analysis can detect only biases that blood lead shares with blood arsenic. The field test kit and its accuracy are not documented in the released materials, the water was not confirmed by laboratory analysis, and the tested source may not be the water the child drinks. The laboratory method for blood arsenic is described only in a study by researchers at the survey’s laboratory partner (<u>Al Fidah et al., 2026</u>), and limits of detection and quality-control results are not public; values at 0.3 µg/L suggest that results below a detection limit were substituted, and total arsenic gives no information on arsenic species. The cause of the February batch difference is unknown, and smaller shifts in other periods could have gone undetected, although adjustment for month absorbs shifts that occur between months. The survey provides no sampling weight for children in both the blood and water subsamples, so the primary analysis was unweighted; the blood subsample weight approximates the weight for this overlap closely, and the weighted estimates were similar (<u>Solon et al., 2015</u>). Relatively few children had high water arsenic, and estimates above 150 µg/L are imprecise. We had no data on diet, including rice intake. Soil arsenic was at the lowest reported value for about a third of children, which limits what the null soil result can show.

Children in the analysis sample came from households selected at random for water testing in clusters across all eight divisions. They resembled the other children with a blood arsenic result (S5 Table), their blood arsenic distribution (median 1.93 µg/L, IQR 1.41-2.85) was close to the survey-weighted median of 1.9 µg/L (IQR 1.4-2.9) reported for 10,495 children in the same survey (<u>Hassan et al., 2026</u>), and the survey-weighted estimates were close to the unweighted ones. The association is therefore likely to hold for children aged 12-59 months across Bangladesh. The absolute blood arsenic values, however, depend on a laboratory whose detection limits and quality-control results are not public, and may not be comparable with values from other laboratories.

### Conclusions

Blood arsenic values in the Bangladesh MICS 2025 rise with source-water arsenic in a graded way, which supports their use in group-level exposure research provided that the February laboratory batch is handled explicitly. Testing household water alone did not identify many of the children with the highest blood arsenic in this sample. Release of the detection limits, batch information, and quality-control results would allow these national data to be used with more confidence.

## Supporting information

S1 Checklist: STROBE checklist

## Acknowledgments

The authors thank the Bangladesh Bureau of Statistics and UNICEF for conducting the Bangladesh MICS 2025 and making the data available.

## Declarations

### Data availability

The Bangladesh MICS 2025 datasets are third-party data owned by the Bangladesh Bureau of Statistics. They are available free of charge to registered users from the UNICEF MICS website (https://mics.unicef.org/surveys), and the conditions of access do not allow the authors to share them. Other researchers can obtain the data in the same way as the authors, without special privileges. The Stata code and the aggregate outputs behind the tables and figures are available on Zenodo at https://doi.org/10.5281/zenodo.25115768.

