## Supplementary material for "Source-water arsenic and blood arsenic in children aged 12-59 months in Bangladesh: a cross-sectional analysis of the Multiple Indicator Cluster Survey 2025": S1-S5 Tables and S1-S2 Figs

### Supporting information

**S1 Table.** Blood metals and hemoglobin by month of collection, all children with a blood result (n = 10,634).

| Month | Children | GM arsenic (µg/L) | GM lead (µg/dL) | GM cadmium (µg/L) | GM mercury (µg/L) | Mean hemoglobin (g/dL) | Collection days |
| --- | --- | --- | --- | --- | --- | --- | --- |
| February | 446 | 4.39 | 3.83 | 1.24 | 1.37 | 10.70 | 24-28 |
| March | 3,045 | 1.93 | 3.89 | 0.31 | 1.91 | 10.91 | 1-27 |
| April | 2,933 | 2.07 | 4.08 | 0.34 | 1.44 | 11.05 | 4-30 |
| May | 3,116 | 2.00 | 4.14 | 0.34 | 1.38 | 10.91 | 1-31 |
| June | 1,094 | 2.11 | 4.06 | 0.29 | 1.34 | 10.94 | 1-28 |
| All months | 10,634 | 2.08 | 4.03 | 0.34 | 1.53 | 10.94 | 1-31 |

GM, geometric mean over valid values, unweighted. Arsenic values exclude 10 children with an undocumented arsenic code (n = 10,624). Hemoglobin is the arithmetic mean. Data source: Bangladesh MICS 2025 (BBS & UNICEF Bangladesh, 2026).

**S2 Table.** February and March-June blood arsenic by division, all children with a blood result.

| Division | February samples | February clusters | GM arsenic, February (µg/L) | March-June samples | GM arsenic, March-June (µg/L) | Ratio |
| --- | --- | --- | --- | --- | --- | --- |
| Barishal | 51 | 15 | 2.67 | 1,038 | 1.66 | 1.6 |
| Chattogram | 74 | 23 | 4.91 | 2,048 | 2.46 | 2.0 |
| Dhaka | 77 | 34 | 4.61 | 1,716 | 1.91 | 2.4 |
| Khulna | 61 | 18 | 4.63 | 1,558 | 2.10 | 2.2 |
| Mymensingh | 25 | 12 | 2.49 | 633 | 2.08 | 1.2 |
| Rajshahi | 51 | 16 | 4.94 | 1,097 | 1.64 | 3.0 |
| Rangpur | 85 | 18 | 6.76 | 1,440 | 1.88 | 3.6 |
| Sylhet | 22 | 6 | 1.92 | 658 | 2.41 | 0.8 |
| Total (8 divisions with February samples) | 446 | 142 | | | | |

GM, geometric mean, unweighted. Data source: Bangladesh MICS 2025 (BBS & UNICEF Bangladesh, 2026).

**S3 Table.** All coefficients of the adjusted model (Model 2).

| Term | GMR (95% CI) | p |
| --- | --- | --- |
| **Source-water arsenic** | | |
| More than 10 to 50 µg/L | 1.56 (1.38-1.76) | <0.001 |
| More than 50 µg/L | 2.19 (1.91-2.49) | <0.001 |
| **Age** | | |
| Age, months | 1.0159 (1.0019-1.0300) | 0.026 |
| Age squared | 0.9999 (0.9997-1.0000) | 0.145 |
| **Sex** | | |
| Female | 1.05 (0.98-1.12) | 0.143 |
| **Area** | | |
| Rural | 1.06 (0.97-1.15) | 0.174 |
| **Division** | | |
| Chattogram | 1.23 (1.07-1.41) | 0.003 |
| Dhaka | 1.09 (0.96-1.23) | 0.178 |
| Khulna | 1.18 (1.03-1.35) | 0.014 |
| Mymensingh | 1.01 (0.86-1.18) | 0.926 |
| Rajshahi | 0.94 (0.81-1.09) | 0.419 |
| Rangpur | 1.10 (0.96-1.26) | 0.169 |
| Sylhet | 1.03 (0.88-1.21) | 0.675 |
| **Wealth quintile** | | |
| Second | 0.95 (0.87-1.05) | 0.305 |
| Middle | 1.03 (0.92-1.15) | 0.567 |
| Fourth | 0.94 (0.84-1.05) | 0.303 |
| Richest | 0.93 (0.81-1.06) | 0.254 |
| **Mother's education** | | |
| Primary | 0.92 (0.81-1.04) | 0.193 |
| Lower secondary | 0.87 (0.77-0.98) | 0.018 |
| Secondary | 0.90 (0.79-1.02) | 0.094 |
| Higher secondary | 0.93 (0.80-1.07) | 0.284 |
| Higher | 0.83 (0.70-0.98) | 0.031 |
| **Main drinking water source** | | |
| Piped | 0.97 (0.88-1.06) | 0.473 |
| Other | 0.85 (0.67-1.08) | 0.185 |
| **Household water treatment** | | |
| Water not treated | 1.07 (0.91-1.26) | 0.395 |
| **Month of blood collection** | | |
| March | 0.49 (0.40-0.61) | <0.001 |
| April | 0.50 (0.40-0.62) | <0.001 |
| May | 0.50 (0.40-0.61) | <0.001 |
| June | 0.53 (0.42-0.67) | <0.001 |

GMR, geometric mean ratio. Reference categories: water arsenic 10 µg/L or less, male, urban, Barishal, poorest quintile, no or pre-primary maternal education, tube well, water treated, February. Data source: Bangladesh MICS 2025 (BBS & UNICEF Bangladesh, 2026).

**S4 Table.** Source-water arsenic as a screen for high blood arsenic, all months.

| Measure | n/N | % (95% CI) |
| --- | --- | --- |
| **Source water above 10 µg/L** | | |
| Sensitivity | 59/111 | 53.2 (43.4-62.7) |
| Specificity | 890/999 | 89.1 (87.0-91.0) |
| Positive predictive value | 59/168 | 35.1 (27.9-42.8) |
| Negative predictive value | 890/942 | 94.5 (92.8-95.9) |
| **Source water above 50 µg/L** | | |
| Sensitivity | 48/111 | 43.2 (33.9-53.0) |
| Specificity | 947/999 | 94.8 (93.2-96.1) |
| Positive predictive value | 48/100 | 48.0 (37.9-58.2) |
| Negative predictive value | 947/1,010 | 93.8 (92.1-95.2) |
| Children with high blood arsenic whose source water was 10 µg/L or less | 52/111 | 46.8 (37.3-56.6) |

High blood arsenic was defined as a value at or above the 90th percentile (4.31 µg/L) of the full analysis sample (n = 1,110). Exact 95% CIs. Data source: Bangladesh MICS 2025 (BBS & UNICEF Bangladesh, 2026).

**S5 Table.** Analysis sample compared with selected children without a valid blood arsenic result and with other children who had one.

| Characteristic | Analysis sample | Selected, no valid blood arsenic result | Other children with a valid blood arsenic result |
| --- | --- | --- | --- |
| Children, n | 1,110 | 581 | 9,514 |
| Clusters, n | 1,009 | 543 | 2,935 |
| Age, months, mean (SD) | 36.4 (13.1) | 33.0 (13.5) | 37.2 (13.2) |
| **Sex** | | | |
| Male | 584 (52.6) | 302 (52.0) | 4,990 (52.4) |
| Female | 526 (47.4) | 279 (48.0) | 4,524 (47.6) |
| **Area** | | | |
| Urban | 275 (24.8) | 174 (29.9) | 2,365 (24.9) |
| Rural | 835 (75.2) | 407 (70.1) | 7,149 (75.1) |
| **Division** | | | |
| Barishal | 109 (9.8) | 32 (5.5) | 979 (10.3) |
| Chattogram | 228 (20.5) | 121 (20.8) | 1,892 (19.9) |
| Dhaka | 203 (18.3) | 171 (29.4) | 1,588 (16.7) |
| Khulna | 156 (14.1) | 69 (11.9) | 1,460 (15.3) |
| Mymensingh | 69 (6.2) | 36 (6.2) | 589 (6.2) |
| Rajshahi | 128 (11.5) | 61 (10.5) | 1,020 (10.7) |
| Rangpur | 146 (13.2) | 54 (9.3) | 1,378 (14.5) |
| Sylhet | 71 (6.4) | 37 (6.4) | 608 (6.4) |
| **Wealth quintile** | | | |
| Poorest | 262 (23.6) | 106 (18.2) | 2,561 (26.9) |
| Second | 263 (23.7) | 108 (18.6) | 2,244 (23.6) |
| Middle | 224 (20.2) | 110 (18.9) | 1,921 (20.2) |
| Fourth | 226 (20.4) | 122 (21.0) | 1,634 (17.2) |
| Richest | 135 (12.2) | 135 (23.2) | 1,154 (12.1) |
| **Mother's education** | | | |
| Pre-primary or none | 81 (7.3) | 34 (5.9) | 669 (7.0) |
| Primary | 207 (18.6) | 89 (15.3) | 1,843 (19.4) |
| Lower secondary | 310 (27.9) | 140 (24.1) | 2,544 (26.7) |
| Secondary | 285 (25.7) | 175 (30.1) | 2,641 (27.8) |
| Higher secondary | 140 (12.6) | 78 (13.4) | 1,031 (10.8) |
| Higher | 85 (7.7) | 65 (11.2) | 785 (8.3) |
| Missing or don't know | 2 (0.2) | 0 (0.0) | 1 (0.0) |
| **Month of blood collection or visit** | | | |
| February | 47 (4.2) | 29 (5.0) | 398 (4.2) |
| March | 314 (28.3) | 195 (33.6) | 2,729 (28.7) |
| April | 302 (27.2) | 136 (23.4) | 2,629 (27.6) |
| May | 327 (29.5) | 156 (26.9) | 2,784 (29.3) |
| June | 120 (10.8) | 65 (11.2) | 974 (10.2) |
| **Source-water arsenic** | | | |
| 10 µg/L or less | 942 (84.9) | 497 (85.5) | Not tested |
| More than 10 to 50 µg/L | 68 (6.1) | 36 (6.2) | Not tested |
| More than 50 µg/L | 100 (9.0) | 48 (8.3) | Not tested |
| Blood arsenic, µg/L, median [IQR] | 1.93 [1.41-2.85] | No result | 1.99 [1.41-2.96] |
| Blood arsenic, µg/L, GM (95% CI) | 2.03 (1.95-2.11) | No result | 2.09 (2.04-2.13) |

Values are n (%) unless stated. Unweighted. The second column holds children selected for blood collection in households with a source-water arsenic result who had no valid blood arsenic result; for children from whom no blood was drawn, month refers to the blood collection visit. The third column holds children with a valid blood arsenic result whose household had no source-water arsenic result. GM, geometric mean; IQR, interquartile range. Data source: Bangladesh MICS 2025 (BBS & UNICEF Bangladesh, 2026).

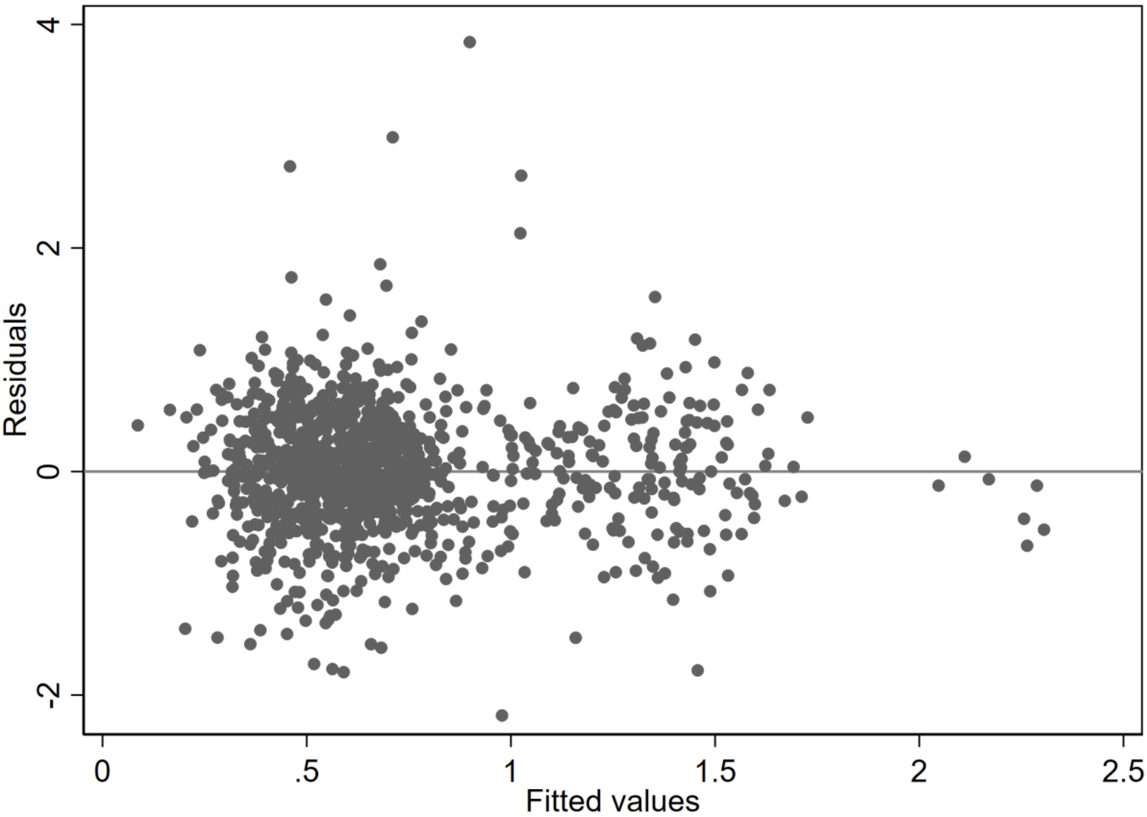


**S1 Fig.** Residuals against fitted values for the adjusted model.

Data source: Bangladesh MICS 2025 (BBS & UNICEF Bangladesh, 2026).

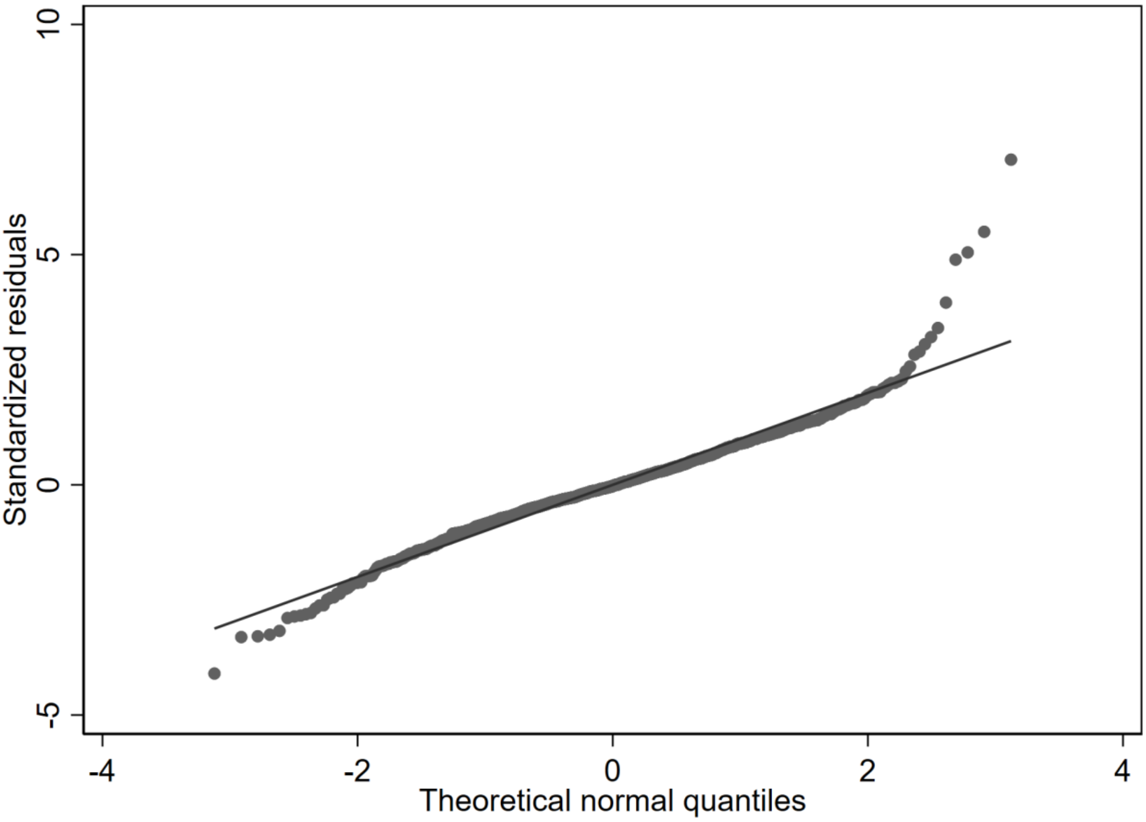


**S2 Fig.** Normal quantile plot of standardized residuals for the adjusted model.

Data source: Bangladesh MICS 2025 (BBS & UNICEF Bangladesh, 2026).
