## Supplementary material for "Source-water arsenic and blood arsenic in children aged 12-59 months in Bangladesh: a cross-sectional analysis of the Multiple Indicator Cluster Survey 2025": S1 Checklist: STROBE checklist

### S1 Checklist. STROBE checklist for cross-sectional studies

Reporting follows the STROBE statement (von Elm et al., 2007)

| Item | Topic | Section | Page(s) in the preprint |
| --- | --- | --- | --- |
| 1a | Title and abstract: design term | Title | 1 |
| 1b | Title and abstract: summary | Abstract | 2 |
| 2 | Background/rationale | Introduction | 3-4 |
| 3 | Objectives | Introduction | 4 |
| 4 | Study design | Methods: Data source and survey design | 4 |
| 5 | Setting | Methods: Data source and survey design | 4-5 |
| 6a | Participants | Methods: Blood collection; Source-water arsenic; Study population | 5-6 |
| 7 | Variables | Methods: Blood collection; Source-water arsenic; Covariates; Statistical analysis | 5-6, 8-9. No effect modifiers were examined |
| 8 | Data sources/measurement | Methods: Blood collection; Source-water arsenic; Household soil arsenic | 5-6 |
| 9 | Bias | Methods: Covariates; Statistical analysis; Discussion; Discussion: Strengths and limitations | 8-9, 18, 20 |
| 10 | Study size | Methods: Study population | 6 |
| 11 | Quantitative variables | Methods: Source-water arsenic; Statistical analysis | 6, 8 |
| 12a | Statistical methods: all methods and confounding | Methods: Covariates; Statistical analysis | 8-10 |
| 12b | Statistical methods: subgroups and interactions | | Not done; no subgroup or interaction analyses were planned or run |
| 12c | Statistical methods: missing data | Methods: Study population; Statistical analysis | 6, 9 |
| 12d | Statistical methods: sampling strategy | Methods: Statistical analysis | 8 |
| 12e | Statistical methods: sensitivity analyses | Methods: Statistical analysis | 9-10 |
| 13a | Participants: numbers at each stage | Methods: Study population; Fig 1 | 6-7 |
| 13b | Participants: reasons for non-participation | Methods: Study population; Fig 1 | 6-7. Reasons blood was not collected and other exclusions at each step are shown in Fig 1 |
| 13c | Participants: flow diagram | Fig 1 | 7 |
| 14a | Descriptive data: characteristics | Results: Study sample and exposure; Table 1 | 10-11 |
| 14b | Descriptive data: missing data | Methods: Study population; Results; Table 1 | 6, 14. Missing categories for maternal education and water treatment are shown in Table 1 |
| 15 | Outcome data | Results: Blood arsenic; Table 1 | 12 |
| 16a | Main results: unadjusted and adjusted estimates | Results: Association with source-water arsenic; Table 2 | 13. Adjustment variables are listed in Methods: Covariates and in the Table 2 notes |
| 16b | Main results: category boundaries | Methods: Source-water arsenic | 6 |

| Item | Topic | Section | Page(s) in the preprint |
| --- | --- | --- | --- |
| 16c | Main results: absolute risk | Results; Fig 2 | 13. The outcome is continuous; absolute levels are given as geometric means by category (Table 1) and predicted geometric means (Fig 2) |
| 17 | Other analyses | Results; Tables 3 and 4; S1-S5 Tables | 12, 14-16 |
| 18 | Key results | Discussion | 17 |
| 19 | Limitations | Discussion: Strengths and limitations | 20 |
| 20 | Interpretation | Discussion; Conclusions | 17-19, 21 |
| 21 | Generalisability | Discussion: Strengths and limitations | 20-21 |
| 22 | Funding | Declarations | Funding statement in the Declarations section of the preprint, page 21 |
